# OnEdge-Net: A Pre-Deployment Quantization-Triage Safety Audit and Feasibility Study for Edge Pneumonia Screening in Low-Resource Clinical Settings

**DOI:** 10.64898/2026.12.07.26369821

**Authors:** McGovern Twumasi Owusu-Bekoe, Paulina Boadiwaa Mensah

## Abstract

Pneumonia is a leading cause of child mortality in Sub-Saharan Africa, where radiologist shortages and unreliable infrastructure render cloud-dependent AI inaccessible. We present OnEdge-Net, a compact convolutional neural network (54,213 parameters; 0.22 MB FP32; ≈93 KB int8) evaluated in a pre-deployment feasibility and safety audit for offline chest X-ray screening. Using illustrative three-tier confidence thresholds (stable, moderate, urgent), OnEdge-Net achieves 0.957 AUC-ROC (95% CI 0.939–0.972), 0.950 sensitivity (95% CI 0.922– 0.975), and 0.752 specificity (95% CI 0.695–0.807) on a primary held-out test set (*n* = 476, derived from non-African public corpora with synthetic African tabular metadata).

This preprint’s primary contribution is an empirical audit of two edge-deployment failure modes. First, int8 quantization is not uniformly safe at decision boundaries: compression alone silently downgraded a true-urgent case to moderate triage, with 74.2% (23/31) of near-boundary cases shifting downward (*p* = 0.011, sign test; *p* = 0.051, *t*-test). Second, zero-shot validation on the genuinely local Nigeria Chest X-ray Dataset (*n* = 1,300 binary subset, Aminu Kano Teaching Hospital) caused specificity to collapse to 0.203 (95% CI 0.173–0.233), which Grad-CAM traced to border/marker shortcut learning, while the downward quantization shift replicated strongly (75.0% of *n* = 92 near-boundary cases, *p* = 4.41×10^-10^). A zero-retraining escalation band (*K* = 1.5, *σ* = 0.0339) retrospective to both cohorts flags 6.9% of cases for manual review with zero observed silent downgrades in-sample. We release this as an honest pre-deployment auditing framework rather than a clinically ready classifier.

## 1. Introduction

Pneumonia accounts for over 740,000 child deaths annually; approximately 50% occur in Sub-Saharan Africa [1], [2]. Chest radiography remains a primary diagnostic tool, but interpretation capacity is severely constrained: roughly one radiologist per 1.1 million people region-wide [3], and only about half of hospitals have reliable electricity access [4], let alone the cloud connectivity or GPU-class hardware most existing AI diagnostic tools assume [5], [6]. Existing systems also typically process cases in arrival order rather than by urgency [7].

OnEdge-Net targets both gaps: a sub-100 KB (int8), fully offline CNN with output structured as a three-tier priority queue (stable/moderate/urgent) rather than a binary label. Deploying at this footprint requires quantization. This paper’s central contribution is a direct empirical audit of whether that compression can silently corrupt the triage decision—and an independent replication of that audit against a second, genuinely local African hospital dataset, which surfaced a distinct generalization failure in the underlying classifier that the triage mechanism alone does not resolve. Consequently, rather than presenting OnEdge-Net as a universally generalizable classifier, we present it as a deployable safety framework— demonstrating how a noise-calibrated escalation band can protect patients from silent quantization failures at the edge while making out-of-distribution collapse explicit.

## II. Related Work

### A. Deep Learning for Chest X-Ray Diagnosis

CheXNet [15] demonstrated that DenseNet-style architectures trained on large public cohorts can match average radiologist performance on pneumonia detection. Deep residual (ResNet [16]) and very-deep (VGG [17]) architectures established the broader feasibility of CNN-based radiograph interpretation. These systems typically require tens to hundreds of millions of parameters and cloud connectivity absent in most African clinical settings [18].

### B. Lightweight Architectures for Edge Deployment

MobileNet [8] introduced depthwise-separable convolutions to reduce computational cost while preserving accuracy. MobileNetV2 [9], EfficientNet [10], ShuffleNet [11], and ExLNet [12] extended this paradigm. Sanida and Dasygenis [13] demonstrated lightweight CNNs on embedded devices for chest X-ray tasks, and PneuNet [14] applies a similar depthwise-separable, multiscale-fusion design specifically to pneumonia detection. None of these studies audit whether post-training quantization is safe for a clinical decision boundary, and none integrate priority triage.

### C. Squeeze-and-Excitation Networks

SE blocks [20] recalibrate channel-wise feature responses via squeeze (global average pooling) and excitation (two fully-connected layers with sigmoid output). They are used here as an established channel-attention component, not claimed as a novel contribution in isolation.

### D. Clinical Triage and Worklist Prioritization

Baltruschat et al. [7] demonstrated AI-driven worklist prioritization in radiology departments under stable infrastructure assumptions. The FIFO deficiency in low-resource clinical AI workflows is documented by Antony et al. [5] and Max-Onakpoya et al. [6]. Diagnostic AI deployment challenges more broadly are surveyed by Koohi-Moghadam and Bae [19].

### E. Explainability

Grad-CAM [21] and Grad-CAM++ [22] generate spatial heatmaps highlighting regions influential to a model’s decision. We use standard Grad-CAM [21] throughout this work (Section III-F).

### F. Cross-Population Generalization Failure

Zech et al. [23] found CNN pneumonia classifiers exploiting hospital-of-origin artifacts rather than pathology, with performance collapsing on an unseen third institution. Musa et al. [24] documented a closely related effect specifically for African populations: source-trained chest X-ray classifiers dropping from 80–97% to 62–72% accuracy on a Nigerian cohort without domain adaptation, using the dataset we validate against in Section VI.

## III. Methods

### A. Dataset and Provenance

Primary training/test set. The ElectricSheep Africa Multimodal Chest X-ray Dataset [25] (4,348 images). Per the dataset’s own card, the imagery is derived from the CoronaHack Chest X-Ray Dataset (Kermany/Mooney pediatric cohort, Guangzhou Women and Children’s Medical Center, China, plus the ieee8023 covid-chestxray-dataset), with synthetic EHR metadata layered on to represent a West African population—the images themselves are not verified African-patient-sourced. Only the accompanying tabular metadata carries the African framing; this is stated plainly so the scope of the primary result is unambiguous. A total of 476 images (11%) were held out as a test set never used in training; the remaining 3,872 were split 80/20 train/validation (Table I). A 3:1 class-weighted loss favored sensitivity.

**TABLE I.**
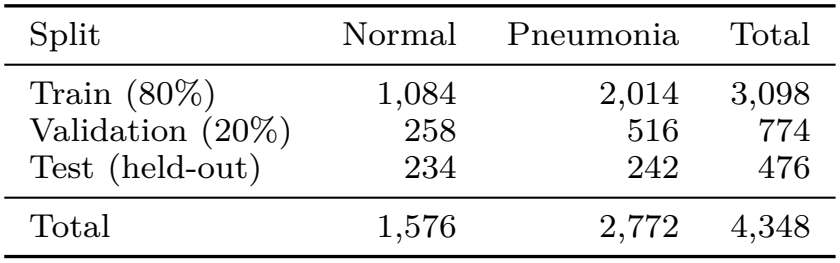
Primary Dataset Split (*N* = 4,348)

Cross-domain validation set (Section VI). The Nigeria Chest X-ray Dataset [24], collected at the Radiology Centre, Aminu Kano Teaching Hospital, Kano, Nigeria. The public Kaggle release (v1) contains 1,950 images (650 each of normal, pneumonia, and tuberculosis)—smaller than the 6,345-image cohort in the source paper, likely a curated public subset. Tuberculosis images were excluded; 650 normal + 650 pneumonia (*n* = 1,300) were used for the binary comparison, with no training performed on this data.

Split-integrity check. We compared the primary training/validation pool (3,872 images) against the primary held-out test set (476 images) using perceptual hashing (pHash, 64-bit). No exact duplicates were found. However, 11 of 476 test images (2.3%) had a near-duplicate (Hamming distance *≤* 5) in the training pool, consistent with the documented multi-image-per-patient structure of the Kermany/Mooney-derived corpus underlying this dataset. Two of the eleven were cross-class matches (a near-duplicate pair spanning normal and pneumonia labels). Patient-identifier metadata is not available in this dataset to confirm patient-level leakage directly; we disclose this as a split-integrity limitation rather than a resolved check (Section VIII). A sensitivity analysis recomputing headline metrics with these 11 cases excluded (Section IV) shows changes within bootstrap sampling noise, indicating the reported performance does not depend materially on the flagged cases, though this does not by itself rule out patient-level leakage undetectable by image hashing.

### B. Preprocessing

Images were forced to 3-channel RGB; CLAHE was applied to the L-channel in LAB space (clipLimit=2.0, tileGridSize=8×8) identically across all splits and both datasets, preventing a preprocessing mismatch from confounding the cross-domain comparison. MobileNetV2-style [*−*1, 1] normalization was applied. Training augmentation comprised horizontal flip, *±*10° rotation, and *±*15% brightness jitter.

### C. Architecture

OnEdge-Net is a depthwise-separable CNN using ReLU6 throughout for quantization stability, with one SE block [20] (reduction ratio 16) after Stage 2 (Table II).

**TABLE II.** OnEdge-Net Architecture (54,213 Parameters, 0.22 MB FP32)

| Stage | Layer | Output | Params |
|---|---|---|---|
| Stem | Conv2D 3 × 3, *s* = 2, BN, R6 | 112 × 112 × 32 | 992 |
| Stage 1 | DW-Sep ×2, ch=32 | 112 × 112 × 32 | 3,136 |
| Stage 2 | DW-Sep ×3, ch=64 | 56 × 56 × 64 | 13,088 |
| SE Block | GAP, FC(4), FC(64) | 56 × 56 × 64 | 580 |
| Stage 3 | DW-Sep ×2, ch=128 | 28 × 28 × 128 | 28,096 |
| Head | GAP, Dense(64), Dropout(0.3) | 64 | 8,256 |
| Output | Dense(1, sigmoid) | 1 | 65 |
| Total |  |  | 54,213 |

An SE ablation shows negligible contribution to headline performance (AUC 0.957 with SE vs. 0.954 without; Fig. 1), so SE is retained for architectural completeness rather than as a load-bearing design choice. Fig. 1 shows training dynamics for both variants: validation metrics remain near-chance for epochs 1–6 before sharp improvement from epoch 7, consistent across both SE and no-SE runs—indicating this delayed convergence is a property of the training schedule/data rather than the SE mechanism specifically.

**Fig. 1.**
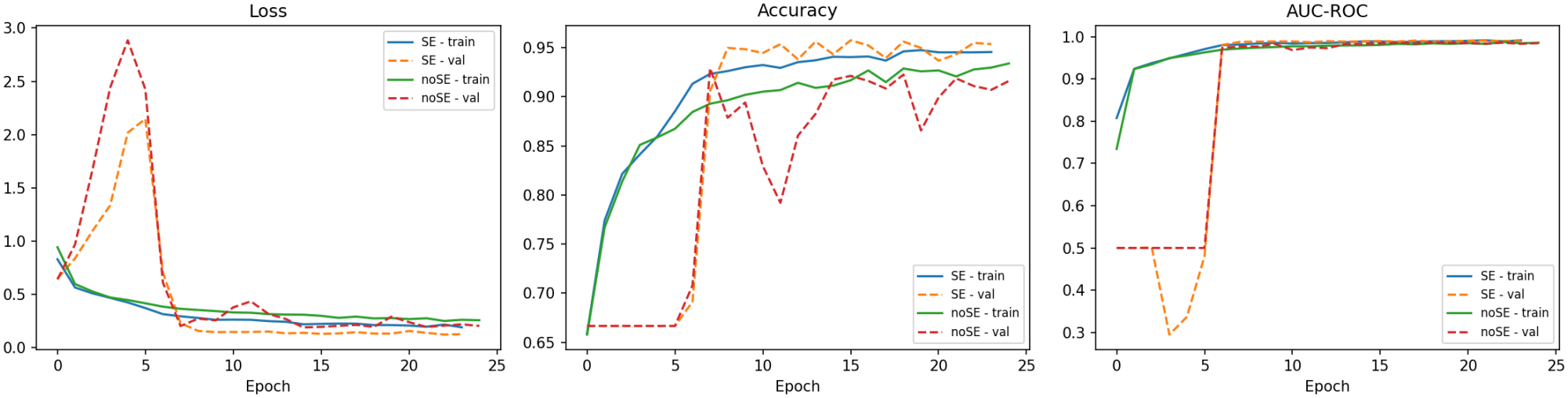
Training dynamics across 25+ epochs for SE and no-SE variants: loss (left), accuracy (center), and AUC-ROC (right).

#### Compute efficiency

Beyond parameter count, we report multiply-accumulate operations (MACs), computed directly from each layer’s real kernel weight shape and its true forward-pass output resolution (not estimated): 101.01M MACs (202.03 MFLOPs) for one 224 × 224 × 3 inference. The single largest intermediate activation tensor is an upper bound on peak memory during inference, distinct from total weight storage; we report both weight size (0.22 MB FP32, *≈*93 KB int8) and this activation bound as separate quantities, since conflating them is a common source of memory-footprint underestimation for edge deployment.

### D. Training

Models were trained with Adam (lr = 10^*−*4^, scheduled down to 2.5 × 10^*−*5^), binary cross-entropy loss, class weights *{*normal : 1.0, pneumonia : 3.0*}*, EarlyStopping (patience=6, monitor=val_auc), max 30 epochs, on a Google Colab T4 GPU (*≈*33 min). The MobileNetV2 [9] baseline was fine-tuned under identical conditions for a fair same-dataset comparison.

### E. Triage Design

Cases are assigned to three illustrative operating tiers by output probability: stable (*<* 0.50), moderate (0.50– 0.80), and urgent (*≥* 0.80) (Table III). These cutoffs serve as prototype thresholds for auditing boundary behavior rather than clinically validated risk tiers. Triage and escalation logic are post-processing applied to the model’s scalar output—not learned parameters, not contained in the exported model file—which allows the escalation mechanism (Section V) to be revised or recalibrated without retraining.

**TABLE III.** Triage Tier Definitions by Output Probability.

| Tier | Probability Score | Clinical Routing |
|---|---|---|
| Stable | < 0.50 | Routine follow-up |
| Moderate | 0.50–0.80 | Prompt review |
| Urgent | ≥ 0.80 | Immediate attention |

### F. Explainability

Grad-CAM [21] heatmaps were generated from the final convolutional layer (s3_b2_pw_act, 28 × 28 × 128), upsampled to 224 × 224, and alpha-blended (0.4) over the CLAHE-enhanced radiograph. This resolves a limitation identified in an earlier stage of this work, in which a Grad-CAM++ [22]-based confirmation gate produced zero activation across all test cases. Standard Grad-CAM [21] on the same target layer produces clear, non-degenerate localization (Fig. 2) and is used throughout Section VI’s diagnostic analysis. The confirmation-gate design is not currently wired into the triage decision; urgent classification uses probability thresholding alone, with Grad-CAM used as a post-hoc diagnostic tool.

**Fig. 2.**
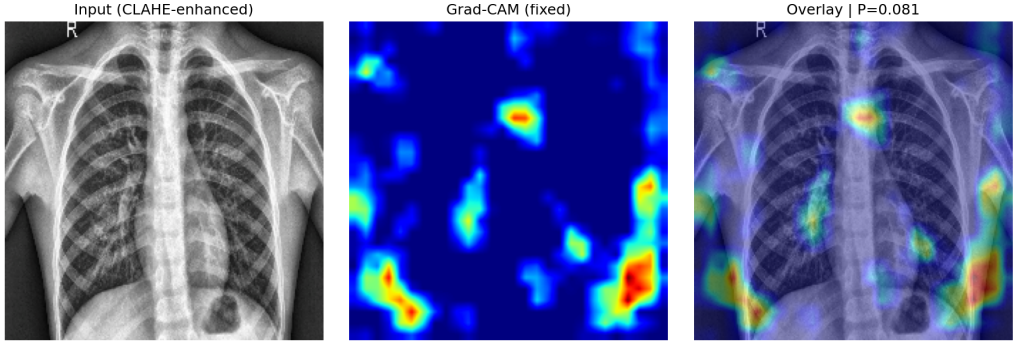
Working Grad-CAM example on the original test set, resolving the previously reported zero-activation limitation.

## IV. Results: Classification Performance

On the primary held-out test set (*n* = 476), OnEdge-Net achieves 0.957 AUC-ROC (95% CI 0.939–0.972), 0.950 sensitivity (95% CI 0.922–0.975), and 0.752 specificity (95% CI 0.695–0.807), with PR-AUC 0.959 (95% CI 0.939– 0.976) and Brier score 0.105 (95% CI 0.083–0.127) via 2,000-resample case-level bootstrap (Table IV, Fig. 3).

**TABLE IV.** OnEdge-Net Performance, Held-Out Test Set (*n* = 476)

| Metric | Value (95% Bootstrap CI) |
|---|---|
| Sensitivity (Recall) | 0.9504 (230/242) [0.922–0.975] |
| Specificity | 0.7521 (176/234) [0.695–0.807] |
| AUC-ROC | 0.957 [0.939–0.972] |
| PR-AUC | 0.959 [0.939–0.976] |
| Brier Score | 0.105 [0.083–0.127] |
| TP / FN | 230 / 12 |
| TN / FP | 176 / 58 |

**Fig. 3.**
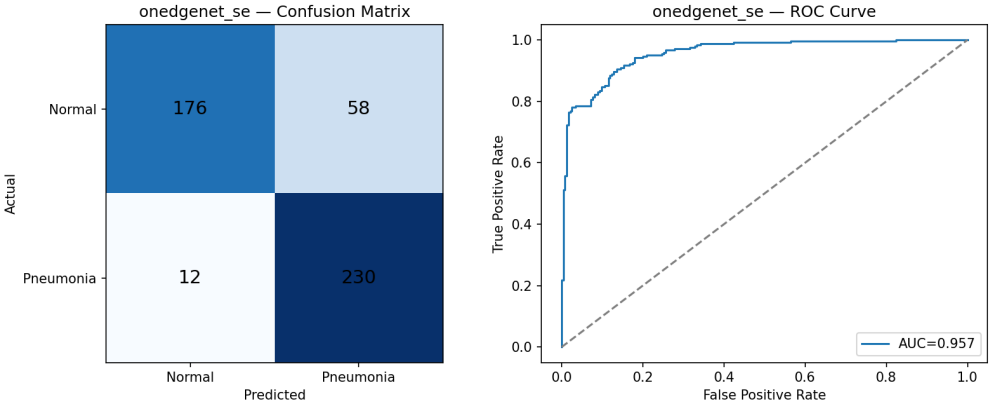
OnEdge-Net confusion matrix and ROC curve on the primary held-out test set (*n* = 476).

Split-integrity sensitivity check. Recomputing Table IV with the 11 near-duplicate-flagged test cases (Section III-A) excluded (*n* = 465) gives sensitivity 0.954, specificity 0.746, and AUC 0.956—changes of +0.004 sensitivity, *−*0.007 specificity, and *−*0.0003 AUC relative to the full test set. These differences lie well within the 95% bootstrap confidence intervals above, indicating the headline result does not depend materially on the 11 flagged cases.

MobileNetV2 (Table V, Fig. 4) achieves marginally higher AUC (0.970) but suffers near-total specificity collapse (0.004): 233 of 234 normal images are misclassified as pneumonia. This reflects convergence to a near-constant-positive operating point under the shared 3:1 class-weighted regime rather than an inherent architectural comparison, demonstrating that high AUC can mask clinically unusable behavior. OnEdge-Net’s more balanced profile, at 45× fewer parameters, is reported as a controlled same-regime comparison (see Fig. 5 for the no-SE variant).

**TABLE V.** Same-Dataset Comparison: OnEdge-Net vs. MobileNetV2 [9].

| Metric | OnEdge-Net | MobileNetV2 |
|---|---|---|
| Sensitivity | 0.950 | 1.000 |
| Specificity | 0.752 | 0.004 |
| AUC-ROC | 0.957 | 0.970 |
| Parameters | 54,213 | 2,422,081 |
| Model size (FP32) | 0.22 MB | 9.69 MB |

**Fig. 4.**
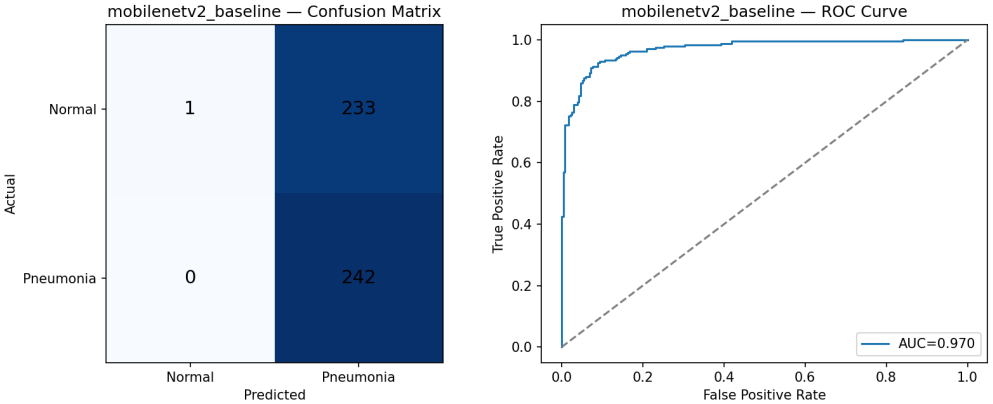
MobileNetV2 baseline confusion matrix and ROC curve on the same held-out test set. Near-total specificity collapse: 233/234 normal cases misclassified as pneumonia.

**Fig. 5.**
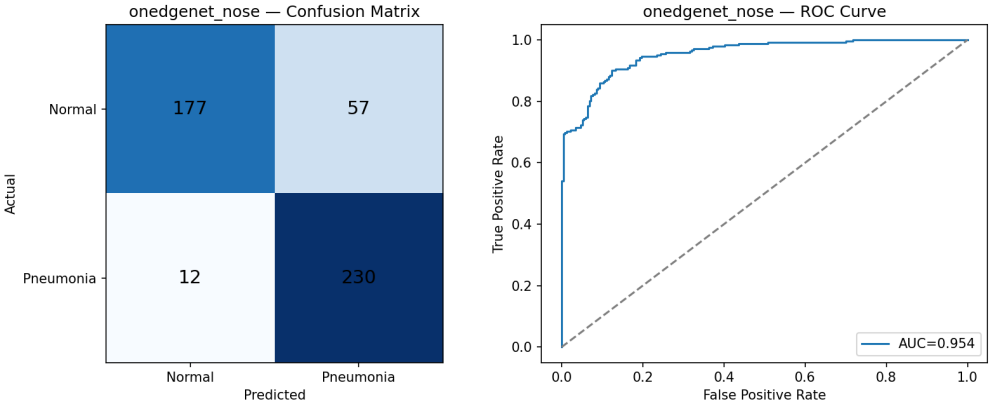
SE-ablation (no-SE) confusion matrix and ROC curve on the held-out test set.

## V. Quantization Safety Audit

Tier agreement (int8 vs. FP32): 99.16% (*n* = 476). One confirmed true-positive pneumonia case was silently downgraded from urgent (FP32: 0.808) to moderate (int8: 0.793)—a shift attributable to numerical precision loss alone, not the underlying image (Fig. 6).

**Fig. 6.**
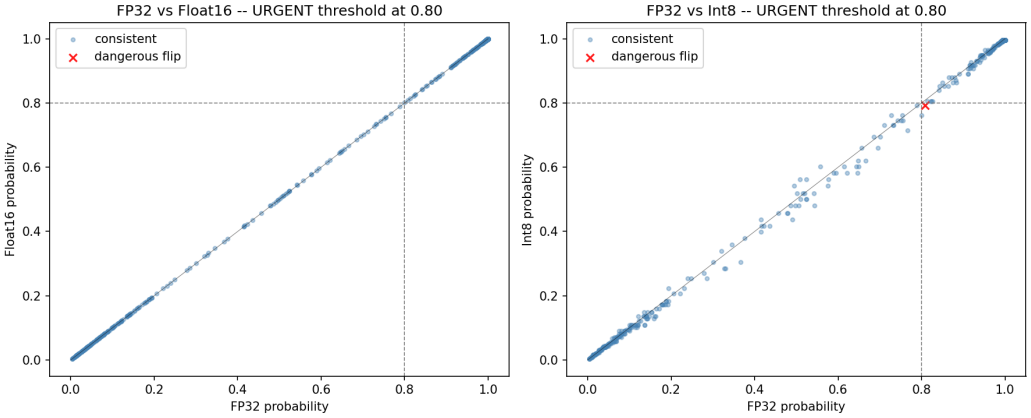
FP32 vs. Float16/Int8 probability scatter with the single dangerous flip marked at the urgent threshold (0.80).

Boundary proximity analysis. Of 31 cases within 0.05 of a tier boundary under FP32, 74.2% (23*/*31) shifted downward under int8 (mean *−*0.0095, *σ* = 0.0257; Fig. 7). A single one-sample, two-tailed *t*-test on the int8-minus-FP32 shift values (testing *H*_0_: mean shift = 0) is used identically for every margin and every dataset reported in this section and in Section VI; this produces *p* = 0.051 (*n* = 31) on the primary test set and *p* = 4.41 × 10^*−*10^ (*n* = 92) in Section VI. Because the *t*-test relies on a normality assumption that is harder to justify at small *n* (*n* = 14–31), we also computed an exact two-sided binomial sign test on the direction of the 31 shifts (23*/*31 negative), which yields *p* = 0.011 (*p* = 0.0107). On its own, the primary *t*-test (*p* = 0.051) is reported honestly as suggestive, corroborated by the sign test (*p* = 0.011) and by independent replication in Section VI. Across boundary-width margins from 0.02 to 0.10 (*n* = 14, 31, 47, 57), the downward direction was consistent at every margin (64.3%, 74.2%, 70.2%, 68.4% negative).

**Fig. 7.**
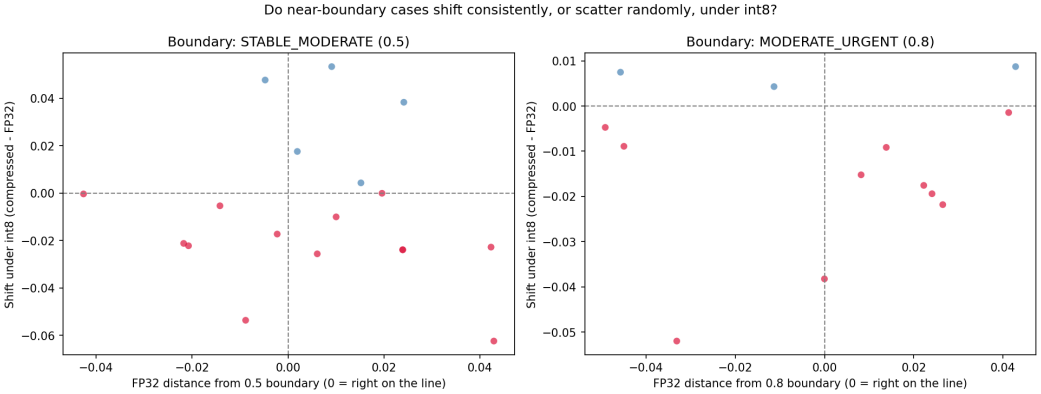
Direction of near-boundary probability shift under int8 compression on the primary test set (*n* = 31 within 0.05 of a tier boundary).

Escalation mechanism. Cases whose int8 probability lies within *K · σ* of a tier boundary (*σ* = 0.0257, measured int8 near-boundary noise SD) are flagged for manual review rather than silently tiered. At *K* = 0.5, no silent dangerous downgrades were observed in the evaluated sample, at a cost of 9*/*476 cases (1.9%) flagged (Fig. 8, Table VI). Note that *K* = 0.5 was selected by inspecting this same evaluated test set; this is an exploratory, in-sample calibration, not an independently validated one (see Section VI).

**TABLE VI.**
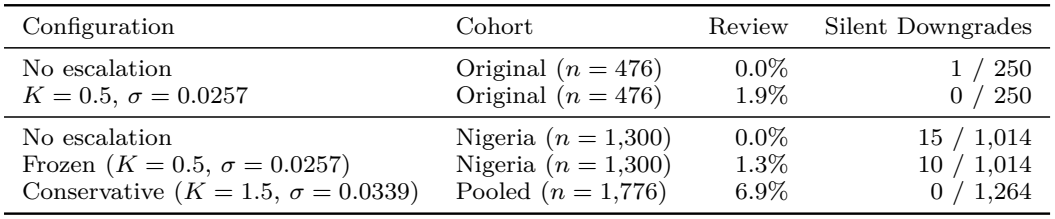
Escalation Band Summary Across Evaluated Cohorts.

**Fig. 8.**
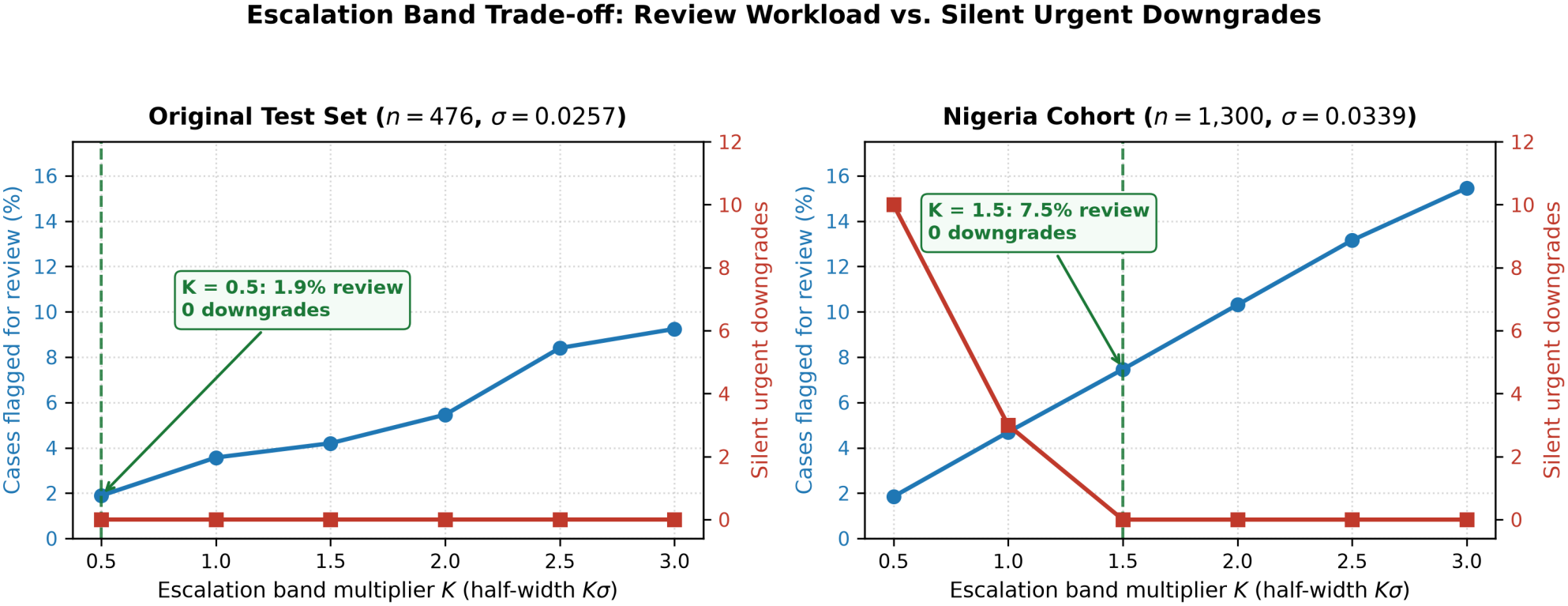
Escalation band trade-off: percentage of patients flagged for manual review vs. silent urgent downgrades remaining across *K* ∈ [0.5, 3.0] for the primary test set (left, *σ* = 0.0257) and the Nigeria cohort (right, *σ* = 0.0339).

Attempted fine-tuning (negative result). A boundary-margin fine-tune with directional noise injection degraded the model (AUC 0.957 *→* 0.935, specificity 0.752 *→* 0.492) via overcorrection toward near-universal positive prediction. Not adopted; reported as a named pitfall for future boundary-robustness attempts.

Edge deployment feasibility. The int8 export occupies *≈*93 KB of flash. ESP32-S3-class hardware with PSRAM (e.g., Seeed XIAO ESP32S3 Sense: 8 MB PSRAM/flash, integrated camera, *≈*$10–14) was identified as suitable based on memory-footprint analysis. Latency figures in this line of work are TFLite-interpreter host-CPU proxies, not physical on-device measurements; physical benchmarking remains future work.

## VI. Cross-Domain Validation: Nigeria Chest X-Ray Dataset

This section reports an independent test of Section V’s findings against genuinely local data from a second African hospital, run specifically to check whether results built on the primary dataset (Section III-A) generalize.

Classification performance dropped substantially. AUC fell from 0.957 to 0.761 (95% CI 0.733–0.787; *n* = 1,300: 650 normal, 650 pneumonia; PR-AUC 0.754 [0.719–0.788], Brier 0.352 [0.330–0.376]). The drop is driven almost entirely by specificity (0.752 *→* 0.203, 95% CI 0.173– 0.233; TP = 627, FP = 518, FN = 23, TN = 132), while sensitivity slightly increased (0.950 *→* 0.965, 95% CI 0.949–0.978)—the model over-flags healthy images rather than missing disease. This direction and magnitude matches Musa et al.’s [24] own reported domain-shift effect on this exact target population.

Threshold recalibration does not close the gap. A Youden-optimal threshold (0.992, far outside any clinically sensible cutoff) yields sensitivity 0.634 / specificity 0.765 (0.643 / 0.765 at unrounded 0.9917)—never approaching the original balance. Since AUC is threshold-independent, this establishes that the 0.761 ceiling reflects genuine loss of class separability, not miscalibration.

Shortcut learning via Grad-CAM. Grad-CAM of false positives (Fig. 9) shows activation concentrated outside lung parenchyma in the highest-confidence errors, consistent with the shortcut-learning mechanism Zech et al. [23] documented for cross-institution chest X-ray classifiers.

**Fig. 9.**
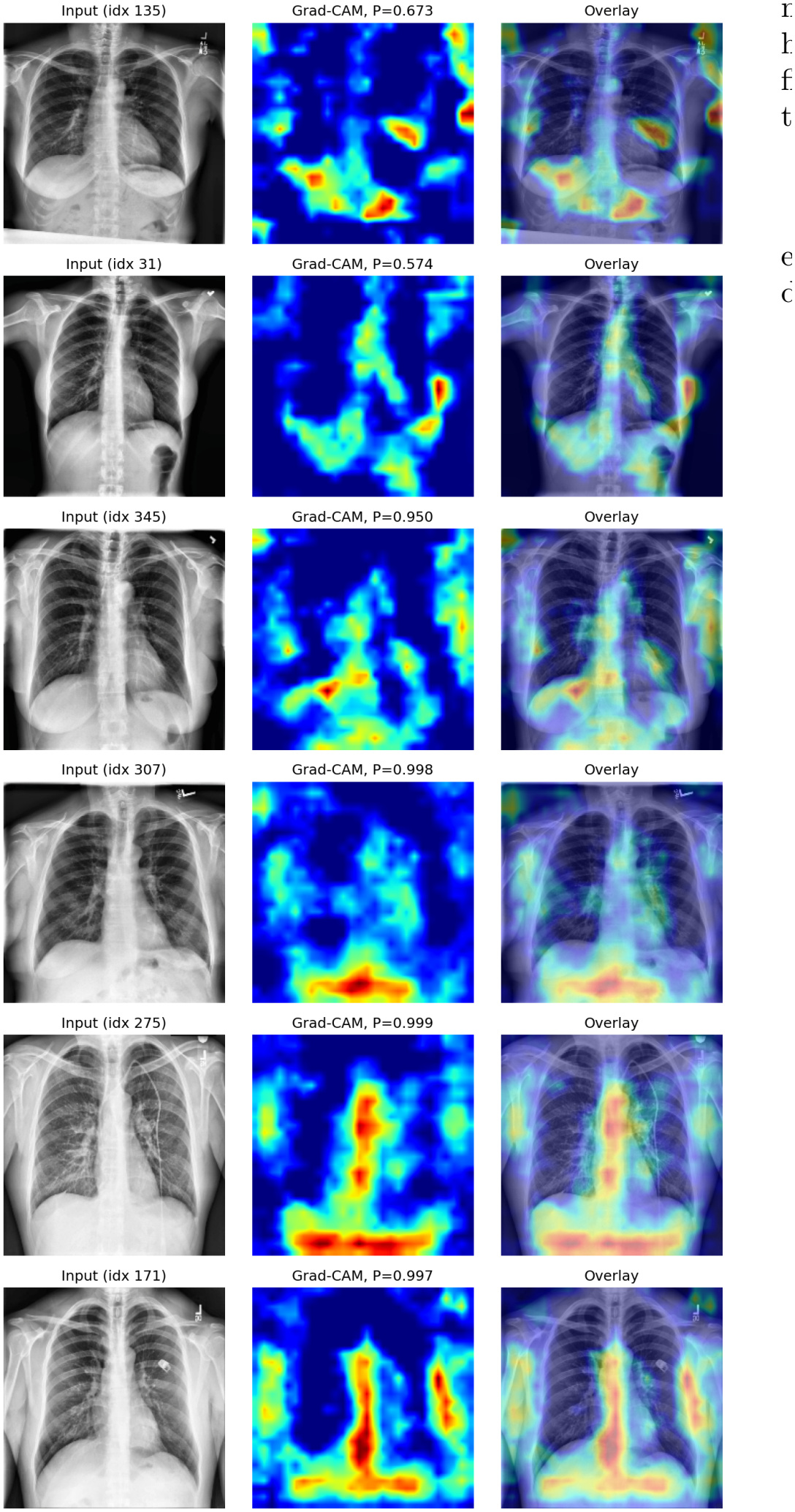
Grad-CAM [21] on six representative Nigeria false positives (normal images misclassified as pneumonia, *P* = 0.574–0.999, with *P* ≥ 0.95 in the bottom four rows). Activation concentrates outside lung parenchyma—image borders, inferior frame margin, and a laterality annotation marker—consistent with shortcut learning [23].

Boundary-shift finding replicated and strengthened. Of 92 near-boundary Nigeria cases (within 0.05 of a tier boundary), 75.0% shifted negative (mean *−*0.0248, *σ* = 0.0339), decisive at *p* = 4.41 × 10^-10^ (vs. *p* = 0.051, *n* = 31 on the primary set). Across all tested margins (0.02, 0.05, 0.08, 0.10; *n* = 37, 92, 149, 195), shifts were consistently negative (83.8%, 75.0%, 72.5%, 71.8% negative; all *p <* 10^-6^). Because Nigeria specificity collapsed to 0.203, many probabilities are miscalibrated or saturated near 0.80–1.0, which increases the raw count of boundary crossings (15 urgent-to-moderate flips).

Escalation band, frozen vs. conservative. Applying the original *K* = 0.5*/σ* = 0.0257 band unchanged to Nigeria data flagged 1.31% of cases but left 10 of 1,014 urgent cases silently downgraded (out of 15 total flips), showing the single-site band does not transfer zero-shot. Using *σ* = 0.0339 and sweeping *K* across both datasets (Fig. 8, Table VI), *K* = 1.5 is the smallest retrospective multiplier yielding zero observed silent downgrades in-sample (6.9% pooled review rate; 7.46% on Nigeria alone). This is an in-sample tuning observation, not an independent safety guarantee (Section VIII).

## VII. Discussion

Two mechanistically distinct findings emerge. First, edge-deployment quantization is not uniformly safe for triage decisions—a directionally consistent, now twice-replicated compression bias exists near tier boundaries, and a noise-calibrated escalation mechanism closes this gap without retraining, though its specific calibration must be sized to the larger of available noise measurements (or recalibrated per deployment site) rather than assumed to transfer as-is. Second, and separately, the underlying classifier exhibits a real, Grad-CAM-documented generalization failure outside its original data distribution— a failure of image-content interpretation, not of the triage/quantization logic layered on top. These require different fixes: the first is addressed within the evaluated cohorts with the caveat above; the second is named honestly as the priority for future work rather than papered over with a rushed retrain (an earlier attempt at a related fix, Section V, degraded the model and was not adopted).

Why aggregate metrics mislead in clinical edge AI. Both our MobileNetV2 comparison and our quantization audit illustrate how standard summary metrics can conceal clinically dangerous failure modes. On the primary test set, MobileNetV2 achieved an AUC-ROC of 0.970— higher than OnEdge-Net’s 0.957—yet misclassified 233 of 234 normal radiographs (specificity 0.004). Likewise, int8 quantization preserved 99.16% overall tier agreement on the primary set and 98.0% on the Nigeria cohort, which would pass typical compression benchmarks; nevertheless, it produced 1 and 15 silent urgent-to-moderate downgrades, respectively, driven by a systematic downward shift near decision boundaries. Evaluating clinical edge models therefore requires auditing operating-point balance and boundary-region stability, not relying on AUC or aggregate agreement alone.

Clinical workload versus safety trade-off. In low-resource clinics with severe radiologist shortages (*≈*1 per 1.1 million people [3]), any escalation mechanism must balance safety against human review capacity. At *K* = 0.5, only 1.9% of primary cases required manual review, while the conservative cross-population band (*K* = 1.5, *σ* = 0.0339) raised the pooled review rate to 6.9% (7.46% on Nigeria alone). Routing roughly 7% of borderline predictions to clinician review—while still triaging over 93% of clear cases automatically—is a practical, tunable operational cost for eliminating silent urgent downgrades without model retraining.

Compactness does not prevent shortcut learning. A common intuition is that parameter-constrained networks resist overfitting by lacking capacity to memorize spurious cues. Our Nigeria evaluation contradicts this: despite having only 54,213 parameters, OnEdge-Net relied on image borders, inferior frame margins, and annotation markers (Fig. 9), collapsing specificity to 0.203 out-of-domain. Architectural compactness solves footprint and power constraints, not dataset-artifact reliance; responsible edge deployment must pair quantization safeguards with domain-robust preprocessing (such as lung-field masking) or target-site domain adaptation.

A plausible mechanistic contributor to the specificity problem. The 3:1 class weighting (Section III-D) was chosen to favor sensitivity, but Table I shows pneumonia was already the majority training class (2,014 vs. 1,084 normal, *≈*65%): the weighting therefore compounds an existing class imbalance rather than correcting an inverted one, placing 3× the loss weight on the class that already had roughly 2× the examples. This is a parsimonious candidate explanation for both the modest specificity on the primary test set (0.752), its near-total collapse on MobileNetV2 (0.004), and its severe degradation on Nigeria (0.203)—a model pushed hard toward predicting the positive class would be expected to degrade specificity first and most severely under any distribution shift. We have not run the ablation (e.g., inverse-frequency weighting, or no weighting) needed to confirm this causally; we name it here as the most parsimonious mechanistic hypothesis and flag the missing ablation explicitly in Section VIII rather than asserting it as demonstrated.

## VIII. Limitations

To keep the scope of this preprint unambiguous, we enumerate every known methodological, empirical, and deployment limitation:

1. Dataset provenance (primary cohort): The primary training/test imagery [25] is derived from Kermany/CoronaHack and is not verified African-patient-sourced; only accompanying synthetic tabular metadata carries that framing. The Nigeria cohort (Section VI) is the only genuinely locally collected African clinical dataset evaluated here.
2. Split integrity and label noise: Perceptual-hash (pHash) comparison found zero exact duplicates between the 3,872-image training/validation pool and the 476-image test set, but flagged 11/476 (2.3%) test images as near-duplicates, including two cross-class matches (‘NORMAL’ vs. ‘PNEUMONIA’) that indicate label noise and potential patient overlap in the source corpus. Excluding those 11 cases changed headline metrics by *<* 0.007 (+0.004 sensitivity, *−*0.007 specificity, *−*0.0003 AUC), though missing patient IDs prevent ruling out patient-level leakage directly.
3. Single train/test split (training variance): All primary results reflect a single 80/20/test split and a single training seed. Our 2,000-resample bootstrap CIs capture patient-level test sampling variance, not multi-seed training variance or *k*-fold cross-validation variance.
4. Original boundary sample size and multiple comparisons: On the primary test set alone, the near-boundary sample is small (*n* = 31 at margin 0.05; *t*-test *p* = 0.051, sign test *p* = 0.011), and we did not apply a formal family-wise multiple-comparison correction across all boundary-width margins and secondary checks. Confidence in the downward quantization shift rests primarily on its independent replication in the Nigeria cohort (*n* = 92, *p* = 4.41 × 10^-10^).
5. Cross-population generalization failure: Specificity does not transfer out-of-domain (0.752 *→* 0.203 on Nigeria), threshold recalibration cannot recover it, and Grad-CAM traces high-confidence false positives to shortcut learning on borders and annotation markers [23]. The classifier as currently trained is not ready for clinical deployment.
6. Escalation band transferability: The original single-site band (*K* = 0.5, *σ* = 0.0257) did not generalize zero-shot to Nigeria (leaving 10 silent urgent downgrades). Moreover, the conservative band (*K* = 1.5, *σ* = 0.0339) was selected using the same two evaluated datasets it is reported on; its zero-shot performance on an unseen third clinical population is untested.
7. Simulated hardware feasibility: Model footprint (*≈*93 KB int8) is verified from the exported TFLite flatbuffer, and MACs (101.01M) are computed analytically from layer shapes, but latency figures are host-CPU TFLite-interpreter proxies. Physical on-device benchmarking (e.g., ESP32-S3 RAM, flash, thermal, and wall-clock latency) has not been performed.
8. Failed boundary-aware fine-tuning: Directional noise-injection fine-tuning degraded AUC (0.957 *→* 0.935) and specificity (0.752 *→* 0.492) via positive-class overcorrection; retraining-based boundary hardening remains open.
9. Untested class-weighting hypothesis: The 3:1 pneumonia weighting compounding an existing majority-class imbalance (Section III-D and Section VII) is a parsimonious mechanistic hypothesis for the specificity problems observed, but the causal ablation (unweighted or inverse-frequency weighting) has not been run.
10. Single-architecture baseline: Same-dataset comparison (Table V) uses only MobileNetV2, and MobileNetV2 has not yet been evaluated on the Nigeria cohort. It is therefore not yet established whether the Nigeria specificity collapse is specific to OnEdge-Net or generic to any model trained on this primary dataset.
11. Priority-queue workflow not separately benchmarked: Triage tiering is implemented as probability-threshold post-processing, but we have not reported tier-wise positive predictive value or a worklist-ordering simulation quantifying wait-time reduction over FIFO. The triage claim is validated only insofar as the underlying tier-assignment probabilities are validated (Sections IV–VI).
12. Exclusion of tuberculosis in Nigeria evaluation: The public Nigeria v1 release includes a third tuberculosis class (650 images) that was excluded to preserve a clean binary normal/pneumonia comparison; multi-class differential triage remains untested.

## IX. Future Work

1. Address the cross-population specificity collapse directly via lung-region masking (to remove border/marker shortcuts) or supervised adversarial domain adaptation per Musa et al. [24], plus ablating the 3:1 class-weighting scheme (inverse-frequency or unweighted).
2. Perform physical hardware validation on ESP32-S3-class microcontrollers, replacing host-CPU latency proxies.
3. Evaluate the fixed conservative escalation band (*K* = 1.5, *σ* = 0.0339) on a genuinely held-out third clinical dataset.
4. Extend baseline comparisons to MobileNetV3-Small and EfficientNet-Lite under matched training, and evaluate all baselines (including the existing MobileNetV2 checkpoint) on the Nigeria dataset.
5. Report tier-wise PPV and a worklist-ordering simulation (priority queue vs. FIFO) as a direct evaluation of the queueing claim.

## X. Conclusion

OnEdge-Net demonstrates that a sub-100 KB pneumonia triage model is feasible at 54,213 parameters (sensitivity 0.950, specificity 0.752 on the primary cohort), while exposing two distinct pre-deployment failure modes: (1) a twice-replicated downward probability shift under int8 quantization near decision boundaries, and (2) severe out-of-domain specificity collapse (0.752 *→* 0.203) on the Nigeria cohort driven by border/marker shortcut learning [23]. A retrospective, zero-retraining escalation band (*K* = 1.5) eliminates observed silent downgrades in-sample at a 6.9% pooled review rate, but awaits validation on an unseen third population alongside domain adaptation and physical hardware benchmarking (Sections VIII–IX). We release this preprint as an honest pre-deployment auditing framework for clinical edge AI.

## Data Availability

All data produced in the present work are contained in the manuscript. The underlying chest radiograph datasets analyzed in this study are publicly available online at Hugging Face Datasets (ElectricSheep Africa Multimodal Chest X-ray Dataset) and Kaggle (Nigeria Chest X-ray Dataset v1).

https://www.kaggle.com/datasets/aminumusa/nigeria-chest-x-ray-dataset

https://huggingface.co/datasets/electricsheepafrica/Multimodal-Chest-X-ray-dataset-for-Normal-and-Bacterial-Pneumonia-in-Africans

## Ethics Statement

This study is a secondary retrospective analysis of two publicly available, de-identified chest radiograph datasets [24], [25]. No new human participants were recruited, no interventions were performed, and no identifiable patient information was accessed; accordingly, institutional review board (IRB) approval and individual patient informed consent were not required.

## Author Contributions

M.T.O.-B. conceived the study, designed and trained the models, conducted the quantization and cross-domain experiments, performed the statistical analyses, and drafted the manuscript. P.B.M. supervised the clinical framing, provided medical interpretation of the triage and error modes, and reviewed and edited the manuscript.

## Data Availability

All datasets analyzed in this study are publicly available: the ElectricSheep Africa Multimodal Chest X-ray Dataset on Hugging Face Datasets [25] and the Nigeria Chest X-ray Dataset (v1) associated with Musa et al. [24] on Kaggle.

## AI Use Statement

Generative AI tools were used to assist with LaTeX formatting, figure preparation, and readability editing of this manuscript. All experimental metrics, statistical tests, and clinical interpretations were verified against saved evaluation outputs.

## References

[1] World Health Organization, “Pneumonia,” Fact sheet, Geneva, Nov. 2022.

[2] UNICEF, “Pneumonia,” UNICEF Data, n.d.

[3] A. Karera et al., “Operational challenges and collaborative solutions in radiology image interpretation: perspectives from imaging departments in a low-resource setting,” J. Med. Radiat. Sci., 2024.

[4] World Health Organization, “Electricity in health-care facilities,” Fact sheet, 2024.

[5] R. Antony et al., “Challenges of AI-driven diagnosis of chest X-rays via smartphones in low-resource settings,” Sci. Rep., 2023.

[6] E. Max-Onakpoya et al., “Augmenting cloud connectivity for rural patient monitoring,” in Proc. ICNC, 2020.

[7] I. M. Baltruschat et al., “Smart chest X-ray worklist prioritization using artificial intelligence,” arXiv:2001.08625, 2020.

[8] A. G. Howard et al., “MobileNets: Efficient convolutional neural networks for mobile vision applications,” arXiv:1704.04861, 2017.

[9] M. Sandler et al., “MobileNetV2: Inverted residuals and linear bottlenecks,” in Proc. IEEE CVPR, 2018, pp. 4510–4520.

[10] M. Tan and Q. V. Le, “EfficientNet: Rethinking model scaling for convolutional neural networks,” in Proc. ICML, 2019, pp. 6105–6114.

[11] X. Zhang et al., “ShuffleNet: An extremely efficient convolutional neural network for mobile devices,” in Proc. IEEE CVPR, 2018, pp. 6848–6856.

[12] A. Kumar et al., “ExLNet: Extremely lightweight CNN for chest radiographs,” Med. Phys., 2023.

[13] E. Sanida and M. Dasygenis, “Lightweight CNN for embedded devices on chest X-rays,” Appl. Intell., 2024.

[14] D. Saranyaraj, V. Shrinaath, A. Nayak, and R. Vishal, “PneuNet: A lightweight convolutional neural network with multiscale feature fusion for automated pneumonia detection from chest X-rays,” Front. Med., 2025.

[15] P. Rajpurkar et al., “CheXNet: Radiologist-level pneumonia detection on chest X-rays with deep learning,” arXiv:1711.05225, 2017.

[16] K. He et al., “Deep residual learning for image recognition,” in Proc. IEEE CVPR, 2016, pp. 770–778.

[17] K. Simonyan and A. Zisserman, “Very deep convolutional networks for large-scale image recognition,” in Proc. ICLR, 2015.

[18] M. F. Hashmi et al., “Efficient pneumonia detection in chest X-ray images using deep transfer learning,” Diagnostics, vol. 10, no. 6, p. 417, 2020.

[19] M. Koohi-Moghadam and K. T. Bae, “Generative AI in medical imaging: applications, challenges, and ethics,” J. Med. Syst., 2023.

[20] J. Hu, L. Shen, and G. Sun, “Squeeze-and-excitation networks,” in Proc. IEEE CVPR, 2018, pp. 7132–7141.

[21] R. R. Selvaraju et al., “Grad-CAM: Visual explanations via gradient-based localization,” in Proc. IEEE ICCV, 2017, pp. 618–626.

[22] A. Chattopadhay et al., “Grad-CAM++: Generalized gradient-based visual explanations for deep convolutional networks,” in Proc. IEEE WACV, 2018.

[23] J. R. Zech, M. A. Badgeley, M. Liu, A. B. Costa, J. J. Titano, and E. K. Oermann, “Variable generalization performance of a deep learning model to detect pneumonia in chest radiographs: A cross-sectional study,” PLOS Med., vol. 15, no. 11, e1002683, 2018.

[24] A. Musa, R. Prasad, and M. Hernandez, “Addressing cross-population domain shift in chest X-ray classification through supervised adversarial domain adaptation,” Sci. Rep., vol. 15, p. 11383, 2025.

[25] electricsheepafrica, “Multimodal chest X-ray dataset for normal and bacterial pneumonia in Africans,” Hugging Face Datasets, 2025.

